# A biomarker-based rapid triage test to guide admission and discharge decisions during the first clinical assessment of febrile children in rural Africa: study protocol for a multicenter, open-label randomised controlled clinical trial (EChiLiBRiST Trial 1)

**DOI:** 10.64898/2026.12.28.26371606

**Authors:** Pere Millat-Martinez, Sádia Mahumana Maúngue, Andrea Alemany, Lola Madrid, Mario Recker, Maria Maixenchs, Rhode Matsanga, Quique Bassat, Inácio Mandomando, Bàrbara Baro

## Abstract

**Background:** In Africa, fever is the most common reason for seeking paediatric health care. Most episodes are self-limiting, but a small proportion progress to life-threatening disease. Current triage strategies are based on the Integrated Management of Childhood Illness (IMCI) guidelines, but IMCI danger signs have poor accuracy and specificity, so children at risk may be sent home. Soluble urokinase plasminogen activator receptor (suPAR) is a marker of immune activation that accurately predicts admission, readmission and death in acutely ill patients, including children with pneumonia, sepsis and malaria. A rapid test quantifies plasma suPAR within 20 minutes, allowing assessment at the point of care. Here we will test whether adding suPAR assessment to IMCI-based triage improves admission/discharge decisions in febrile children attending outpatient clinics in rural Africa.

**Methods:** This is a multi-country, open-label, two-arm, parallel-group superiority trial, randomised by 7-day period, in outpatient departments in Mopeia (Mozambique) and Lambaréné (Gabon). Children aged ≥2 to <60 months with fever for 7 days or less, hypothermia or suspected severe infection will be allocated (1:1) to IMCI-based standard of care (control arm) or to IMCI enhanced by suPAR measured with the suPARnostic® Quick Triage test (intervention arm). In the intervention arm, children with suPAR ≥4 ng/mL (≥6 ng/mL if malaria is confirmed) will be admitted for observation. A total of 5,212 children (2,606 per country) will be enrolled and followed up on days 3, 7 and 28 post-discharge. The primary outcome is inappropriate discharge at the first clinical assessment, defined as a composite of WHO danger signs on day 1 or day 3, or re-consultation, admission, or death by day 7 in discharged children. Secondary outcomes include secondary consultations, admissions and mortality at days 7 and 28 post-discharge, length of hospital stay, and serious adverse events.

**Discussion:** This trial will provide robust evidence on whether introducing a point-of-care test for suPAR assessment at the first clinical presentation improves the safety and appropriateness of admission and discharge decisions for febrile children in low-resource settings. The results will inform the potential benefit of integrating host-response biomarker measurement into paediatric triage guidelines.

**Trial registration:** ClinicalTrials.gov, NCT06422338. Registered on 5 October 2024, https://clinicaltrials.gov/study/NCT06422338.

**Structured summary:** 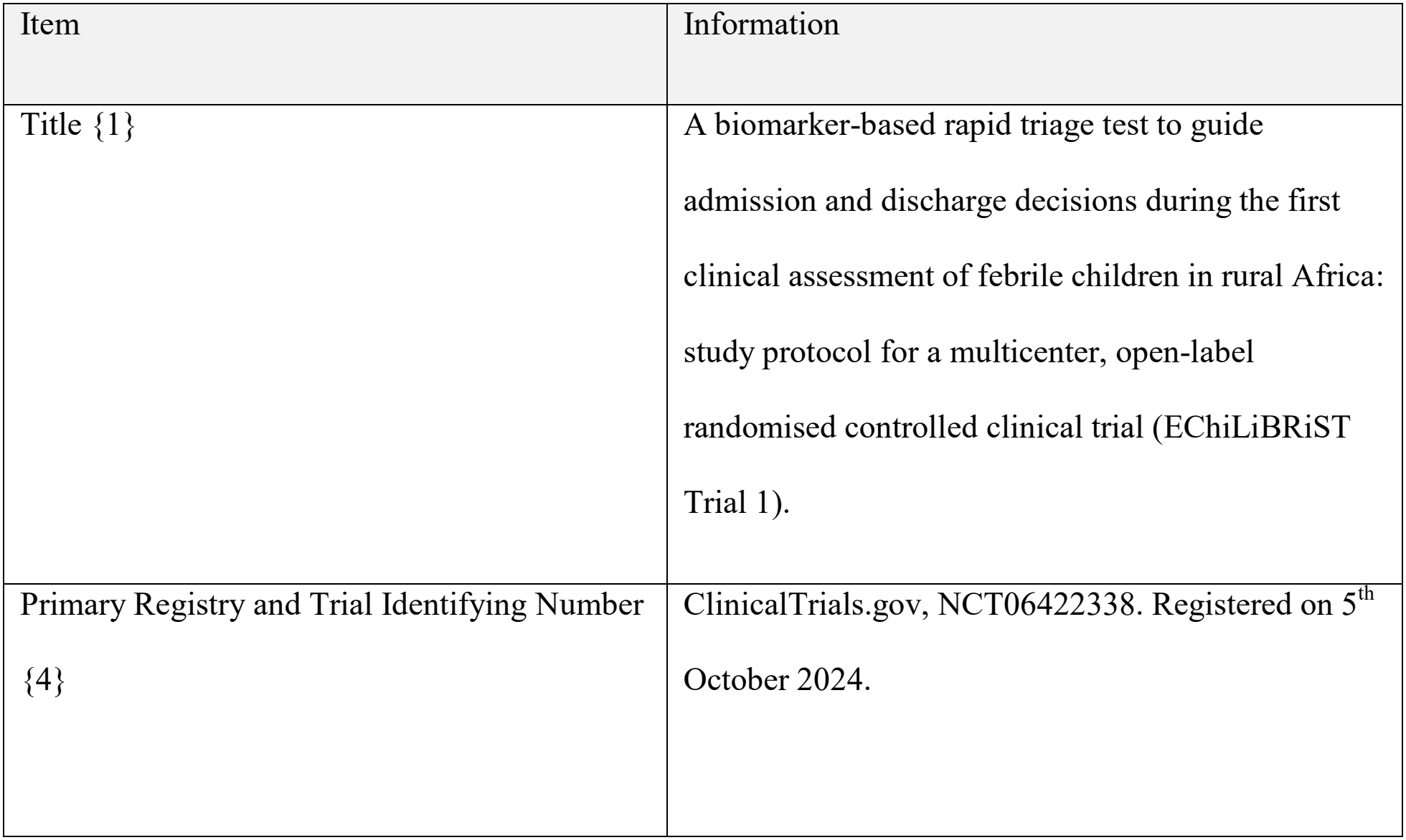

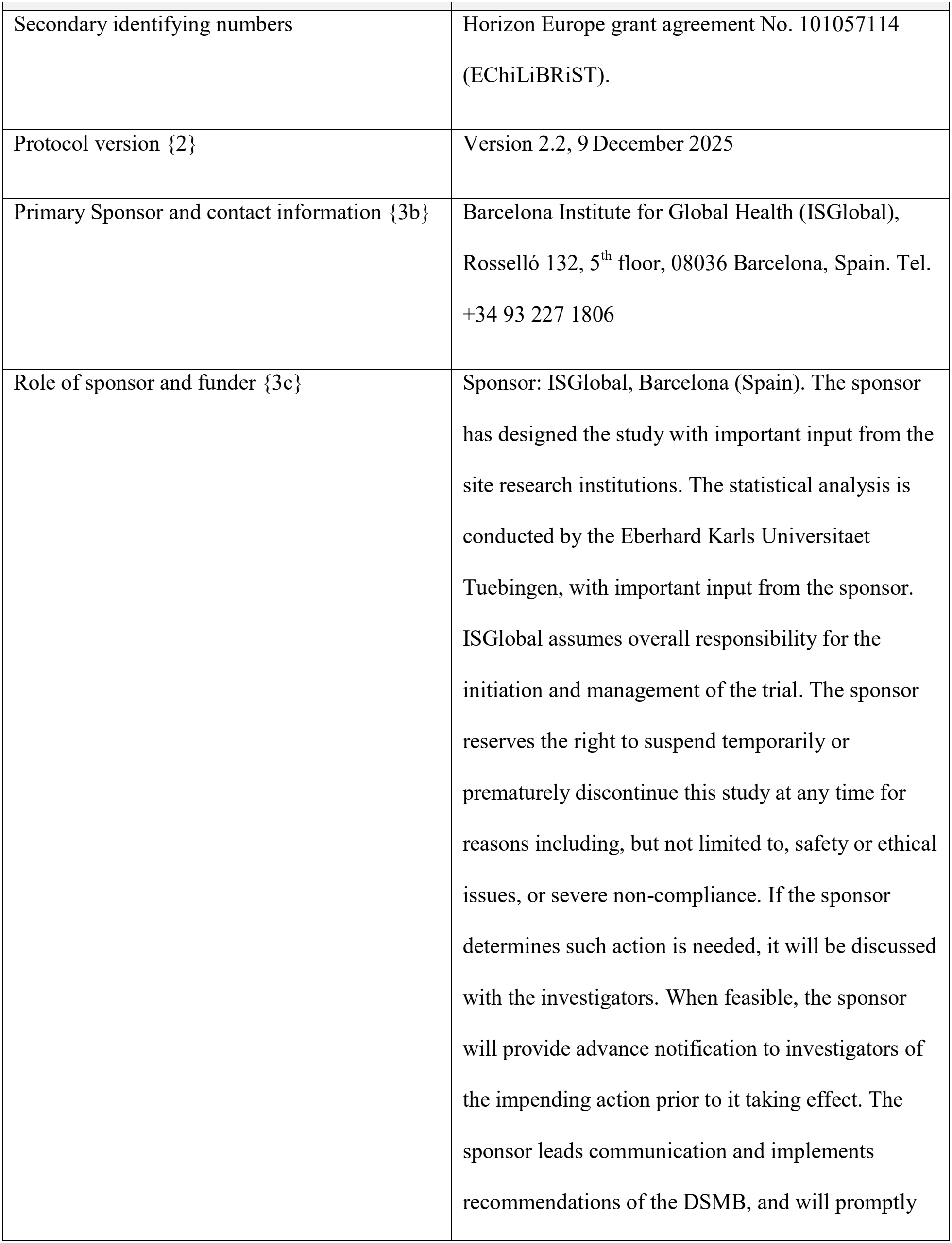

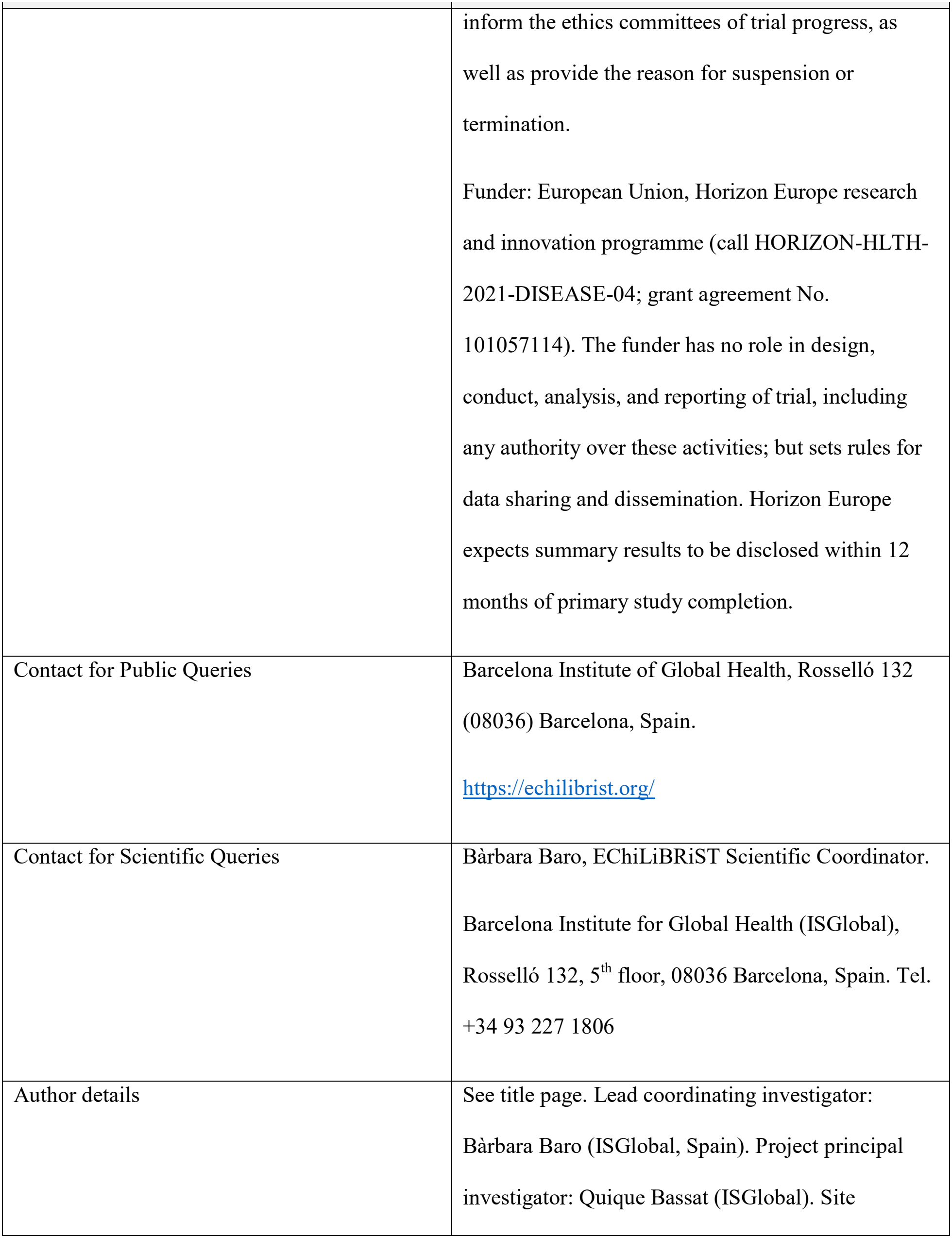

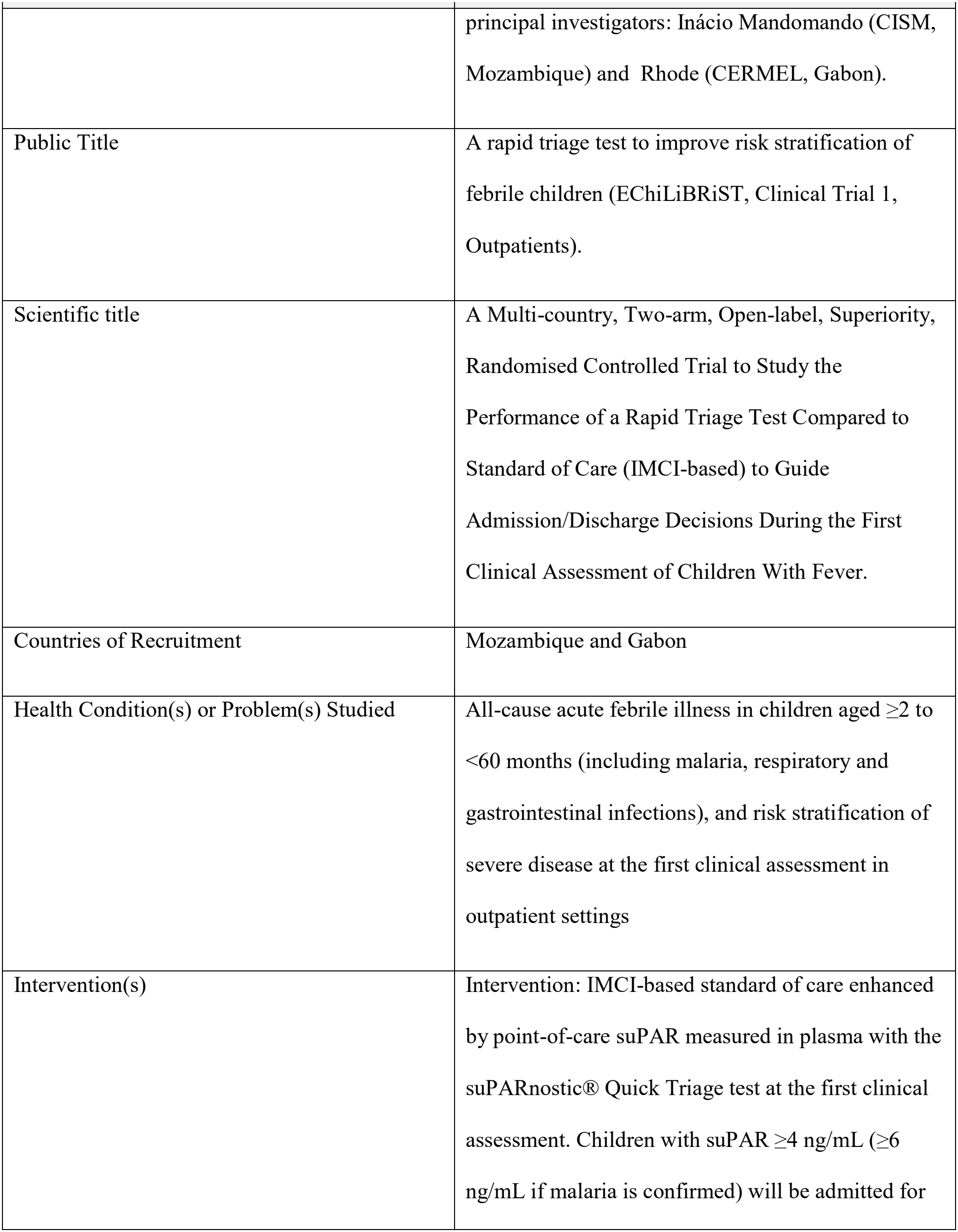

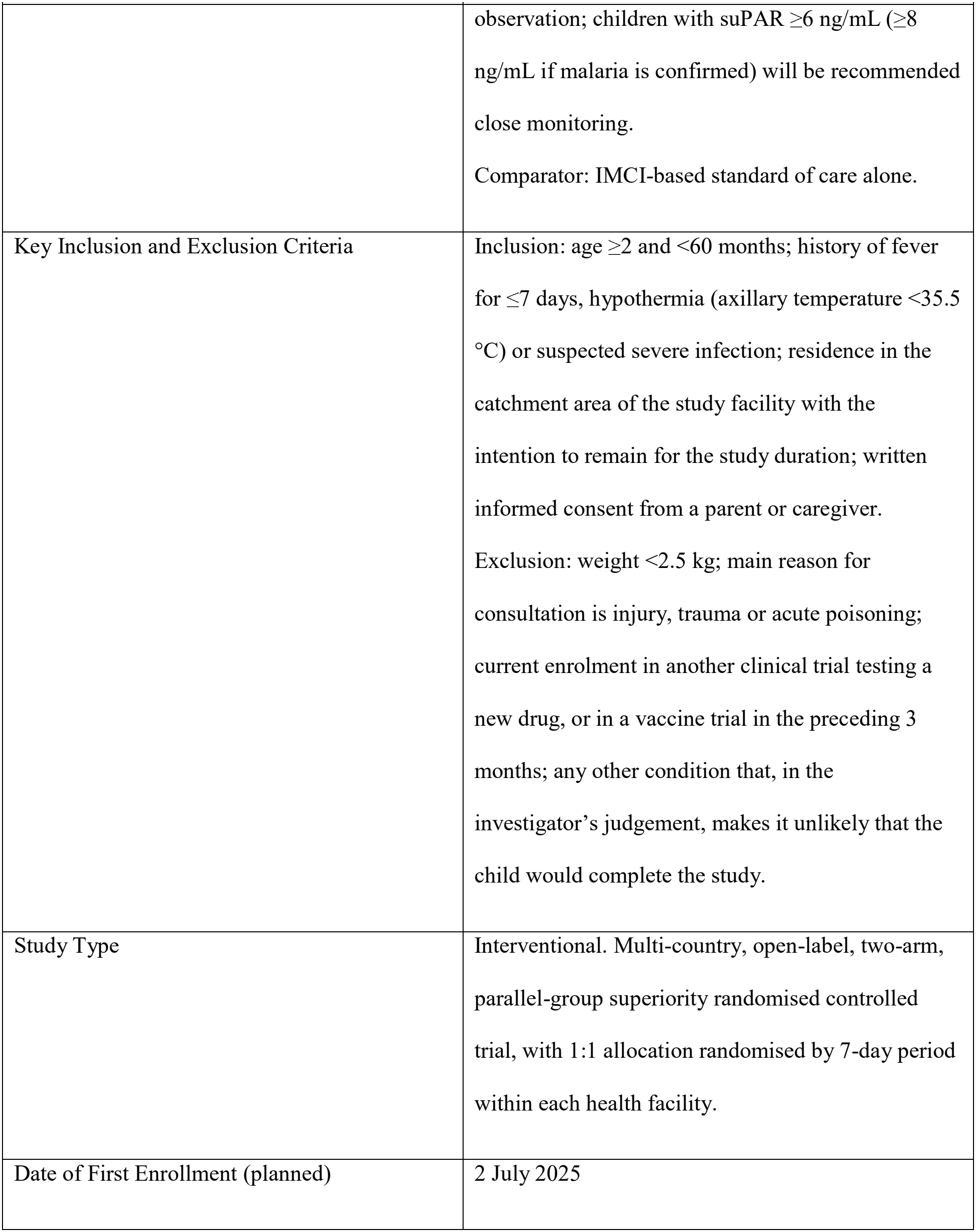

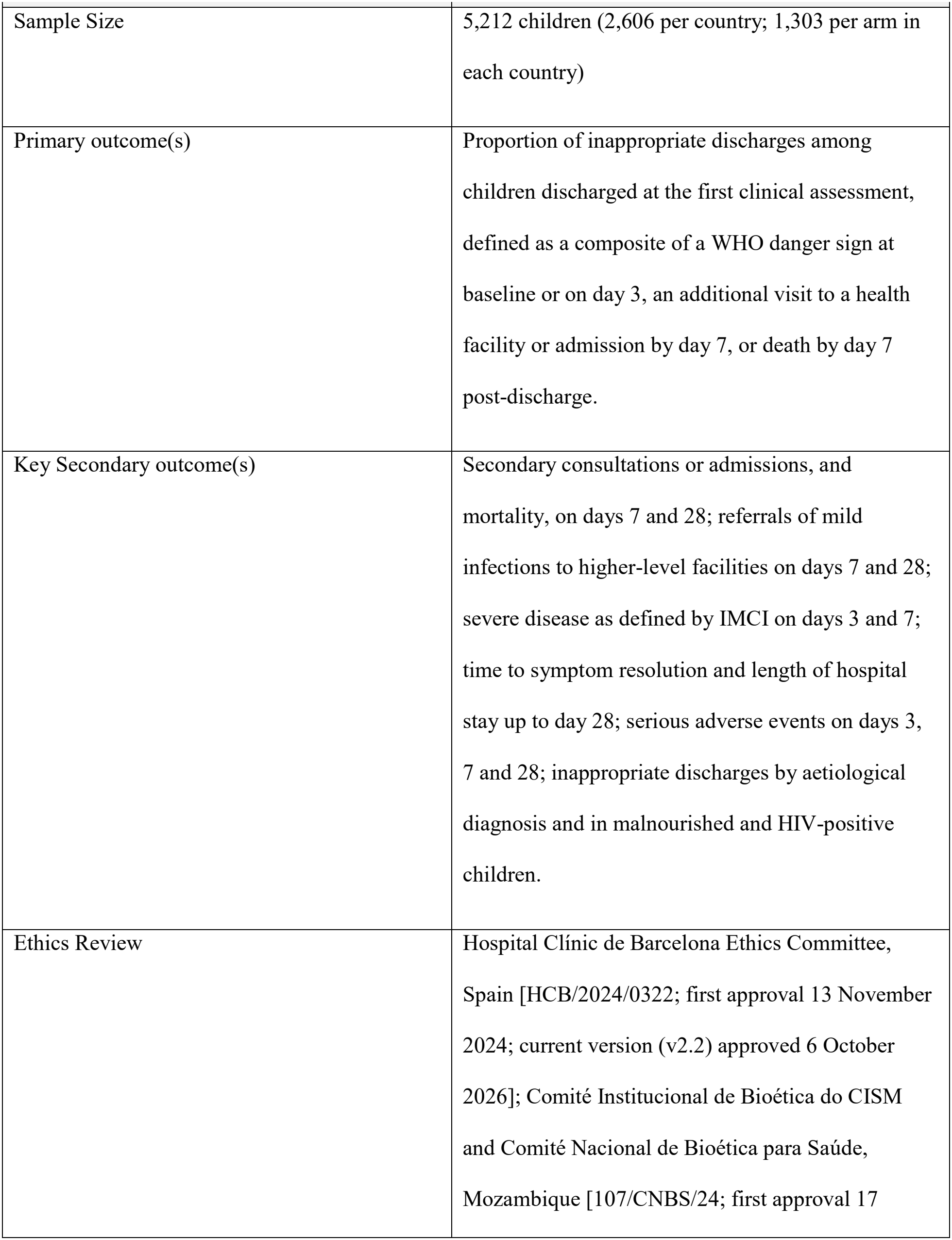

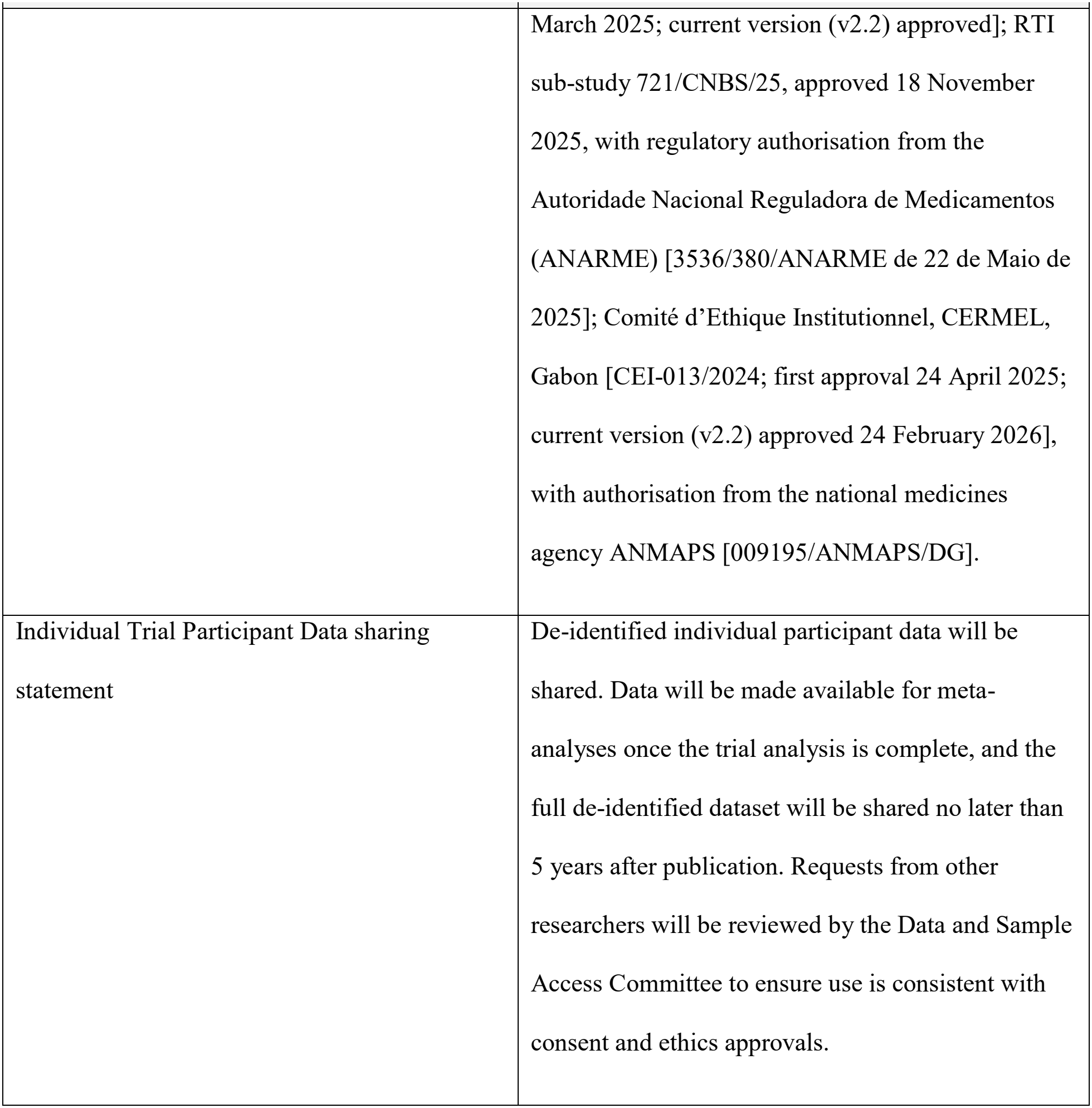

## Introduction

### Background and rationale

Low- and middle-income countries (LMICs) account for around 99% of child mortality, and infectious diseases remain the leading causes of death in children under 5 years-old, particularly in sub-Saharan Africa [1]. Fever is the cardinal sign of most of these infections and one of the most common reasons for seeking care, with more than one billion febrile episodes in children each year [2]. Although most episodes are uncomplicated or self-limiting and can be managed conservatively or at home, a small proportion (<1%) is potentially life-threatening and require prompt referral or admission [3]. Early in the course of illness, these children are difficult to distinguish from the majority who is not at risk, because the initial presentation of severe infection is often subtle and non-specific [2].

The World Health Organization (WHO) developed the Integrated Management of Childhood Illness (IMCI) guidelines to help health workers recognise danger signs that trigger referral or admission [4]. IMCI has contributed to reducing child mortality [5], but its performance can vary substantially. Danger signs have limited accuracy and specificity, particularly in young infants, because of the overlap in symptoms between paediatric infections [6–8]. Moreover, IMCI performance highly depends on clinical expertise available and adherence to the guidelines is often poor, resulting in suboptimal triage, referral and admission practices [9, 10]. Failure to rapidly identify the minority of febrile children at risk of dying is associated with an increased risk of mortality [11]. It also causes inappropriate referrals, admissions and antimicrobial use in children with self-limiting illness, which further strain fragile health systems and unnecessarily consume the available scarce health resources. A global stakeholder consultation recently identified guiding referrals from the community to higher-level care as a priority use case for prognostic tools in febrile illness [12]. A second generation of triage tools that complements clinical algorithms is therefore needed.

Life-threatening infections share common pathways of host response, in which immune and endothelial activation lead to microvascular dysfunction, organ failure and death [13]. Measuring mediators of these pathways at first presentation can identify individuals at risk of severe and fatal outcomes [14]. Among these markers, soluble urokinase plasminogen activator receptor (suPAR) has shown one of the strongest and most consistent associations with poor outcome. suPAR is the soluble form of the receptor uPAR, expressed mainly on immune, endothelial and smooth muscle cells [15]. It is released upon immune activation and reflects the overall level of systemic inflammation, with plasma levels of around 2–3 ng/mL in healthy adults [16]. In observational studies of acutely ill adults, suPAR is associated with disease severity, intensive care admission, readmission and mortality, and improves the performance of severity and mortality prediction scores [17–22]. Across these studies, suPAR levels below 4 ng/mL indicate a good prognosis and support discharge, whereas levels above 6 ng/mL identify patients at high risk who should be admitted [18, 21].

Predictive value of suPAR has also been demonstrated in specific infectious diseases. It predicts disease progression and mortality in people living with HIV, independently of CD4 count and viral load [23]. In active tuberculosis, each 1 ng/mL increase is associated with a 46% increase in mortality [24, 25]. suPAR also predicts case fatality in bacteraemia, with an area under the receiver operating characteristic curve (AUROC) of 0.84 [26, 27], and in-hospital death in children with severe malaria, with an AUROC of 0.92 [28]. In COVID-19, a level of 6 ng/mL or more has been associated with a high risk of negative outcomes [29] and was used to select patients for immunomodulatory treatment in a randomised trial [30].

Evidence in children is scarcer, but suggests that suPAR performs similarly well in the main causes of severe febrile illness. suPAR levels are higher in severe than in non-severe pneumonia [31, 32] and distinguish sepsis in neonates and older children [33–35]. They also predicted in-hospital death in children with severe malaria [28] and 28-day mortality in all-cause febrile children [36]. Because children with malaria have higher suPAR levels than children with other infections, even when the disease is uncomplicated, a malaria-specific threshold is needed to avoid unnecessary admissions in endemic settings [28, 37, 38].

A rapid, quantitative test makes suPAR-guided triage feasible at the first clinical assessment in outpatient settings. The suPARnostic® Quick Triage test (ViroGates, Denmark) is a lateral flow assay with a portable reader that quantifies suPAR from 10 µL of EDTA plasma in 20 minutes. In adults with moderate COVID-19, its prognostic accuracy to predict the need for supplemental oxygen was comparable to that of ELISA (AUROC 0.73 vs 0.70) [39].

Altogether, the prognostic value of suPAR is well established, but even if a point-of-care test is available, evidence that suPAR could improve triage decisions in children is, however, limited to observational studies, mostly in hospitalised patients. No randomised trial has assessed whether providing suPAR results to clinicians at the first clinical assessment improves admission and discharge decisions for febrile children in low-resource settings, where the burden of severe paediatric infections is higher.

EChiLiBRiST (Enhancing Children’s Lives with Biomarkers for Risk Stratification and Triage) Clinical Trial 1, Outpatients, aims to fill this gap. It will compare IMCI-based triage alone with IMCI-based triage enhanced by point-of-care suPAR assessment among febrile children attending outpatient departments in Mozambique and Gabon. Children below 2 months of age will be excluded as IMCI guidelines are different for this age group.

### Explanation for the choice of comparators

The control arm is the current standard of care at both sites: clinical assessment and management according to national guidelines based on WHO IMCI. IMCI is the internationally recommended approach to the triage and management of sick children in primary care in LMICs, so it is the appropriate comparator to assess the added value of a prognostic biomarker. Before the trial starts, all routine clinical staff and study clinicians will be trained or retrained on IMCI.

### Objectives

#### Hypotheses

The primary hypothesis is that adding point-of-care suPAR to IMCI-based assessment at the first clinical presentation of febrile children aged ≥2 to <60 months decreases the inappropriateness of discharge decisions, and so reduces the number of children at risk of severe disease and death who are sent home. We further hypothesise that this strategy reduces secondary consultations, admissions, mortality, referrals of mild infections, time to symptom resolution and length of hospital stay, regardless of the cause of fever. We also hypothesize that several other endothelial and immune activation markers proposed to enhance triage predict 28-day mortality and other adverse outcomes. Finally, we hypothesize that markers of mucosal immune response could predict outcome and guide antibiotic treatment, independently or alongside blood levels of novel biomarkers.

#### Primary objective

To compare the “inappropriateness of discharge decisions” made at the first clinical assessment of febrile children aged ≥2 to <60 months between IMCI-based standard of care (control arm) and IMCI enhanced by suPAR levels measured with suPARnostic® Quick Triage (intervention arm).

Inappropriate discharge is defined as a composite of (fulfilling at least one of the following):

a. Presence of WHO-proposed danger signs at baseline in discharged children;
b. Presence of WHO-proposed danger signs on day 3 post-discharge;
c. Requirement for additional visit at the health facility or admission by day 7 post-discharge
d. Death by day 7 post-discharge.

The absence of any of these endpoints will be considered an appropriate discharge.

#### Secondary objectives

To compare differences between arms in:

1. Secondary consultations or admissions at days 7 and 28.
2. Mortality at days 7 and 28.
3. Referrals of mild infections to higher-level facilities at days 7 and 28.
4. Diagnosis of severe disease as defined by IMCI at days 3 and 7.
5. Time to symptom resolution up to day 28.
6. Length of hospital stay up to day 28.
7. Serious adverse events (SAEs) at days 3, 7 and 28.

In addition, to compare:

8. The “inappropriateness of discharge decisions” by major aetiological diagnosis (malaria, respiratory and gastrointestinal infections) and in malnourished and HIV-positive children.
9. The “inappropriateness of discharge decisions” based on IMCI enhanced by suPAR levels quantified with suPARnostic® and other markers with that based on the clinical scores ED-PEWS, LqSOFA and LODS.
10. Secondary consultations, admissions, mortality and length of hospital stay in both arms with routine healthcare data.
11. Levels of suPAR, soluble triggering receptor expressed on myeloid cells-1 (sTREM-1) and other circulating markers of endothelial function, angiogenesis, inflammation and intestinal barrier function at baseline and day 3.

#### Exploratory objectives

1. To compare differences between arms in secondary consultations, admissions and mortality at day 91.
2. To validate the accuracy of a new sTREM-1-based point-of-care test for risk stratification, using prospectively collected samples.
3. In a sub-study of children with respiratory tract infection (RTI): to measure mucosal immune markers and their association with severity and antibiotic treatment, to characterise the interplay between mucosal microbiota, immune response and susceptibility to infection, and to contribute digital lung auscultations to the development of the DeepBreath algorithm.

## Methods: Patient and public involvement, and trial design

### Patient and public involvement

Patients and the public were not involved in the design of this study. The study was developed by the clinical research team based on scientific and clinical considerations. However, previous to participant’s recruitment and during the study, local authorities and community members will be informed about the study and will be invited to provide their input. Feedback about project activities will be provided on regular bases through the Community Advisory Boards (CAB) and Community Liaison Officers from each Institution. Rumor surveillance will also be incorporated to detect and promptly address any misunderstandings that may arise. Results will be disseminated to the community once the study is completed.

### Trial design

This is a multi-country, open-label, two-arm, parallel-group superiority trial with a 1:1 allocation ratio. The unit of randomisation is a 7-day period within each health facility: all eligible children enrolled at a facility during a given week receive the strategy allocated to that week. It will be conducted in outpatient departments in Mozambique and Gabon and will enrol a total of 5,212 febrile children (2,606 per country). Participants will be allocated to IMCI-based standard of care (control) or IMCI-based standard of care enhanced by point-of-care suPAR (intervention). The trial design is summarised in Figure 1.

**Figure 1.**
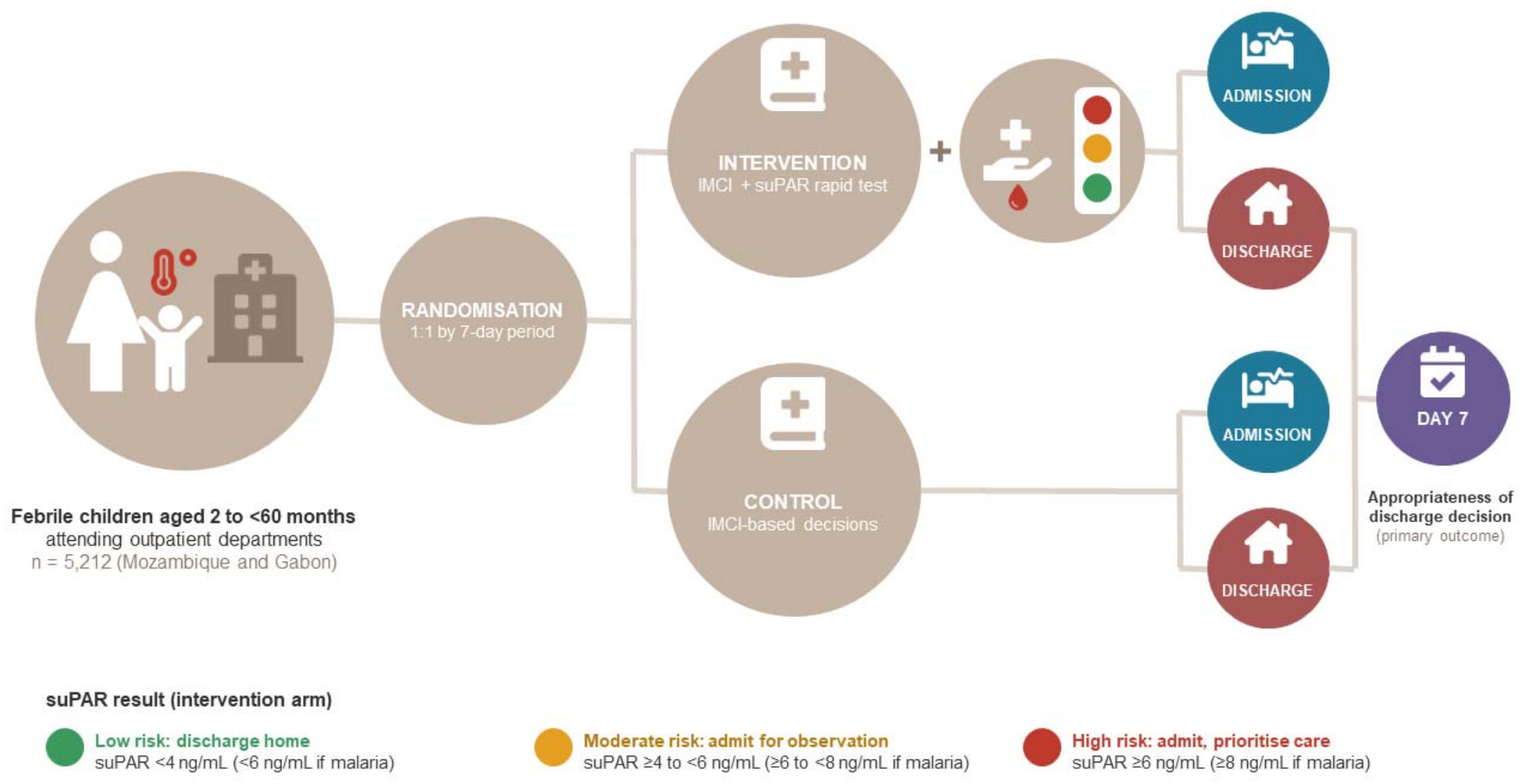
Study design

All participants will undergo two clinical assessments on day 1. The primary outcome is based on the first assessment, which reflects routine practice. The final decision on admission or discharge is based on the second assessment, which ensures the safest possible care within the trial.

<u>First clinical assessment:</u> a health worker of the facility will evaluate all participants following IMCI, as per routine practice. This evaluation guides clinical diagnosis, treatment and the decision to admit, refer or discharge. In the control arm, the decision to admit, refer or discharge is based on the IMCI evaluation alone, while in the intervention arm, clinicians will have the suPAR level available to guide these decisions.

In both arms, clinicians will record their examination findings, diagnosis, treatment, decision and the reason for it. In the intervention arm, they will also record whether they used the suPAR result for their decision, how useful it was (scale of 1 to 10), and whether it confirmed their decision, resolved doubts or changed their initial conclusion.

<u>Second clinical assessment.</u> After the first decision, an independent study clinician will perform a full physical examination and a systematised IMCI-based evaluation in a separate room to detect danger signs or severity criteria that may have been missed. This assessment will also include anthropometry (weight, height and mid-upper arm circumference), vital signs including oxygen saturation, and the clinical scores ED-PEWS, LqSOFA and LODS [40–42]. Any child from either arm with a newly identified danger sign or admission criterion will be admitted or referred. The second assessment will not overturn an admission decided by the first clinician for any clinical reason (even in those with a low-risk suPAR level). The study clinician will also check that the treatment prescribed agrees with national guidelines.

All participants will receive treatment according to routine practice and national guidelines for their diagnosis (for example, antimalarials for malaria or antibiotics for pneumonia), administered by the facility’s clinical staff, including during admission.

After the study visit on Day 1, all participants will have follow-up evaluations by study clinicians on days 3 and 7 post-enrolment, or at any time in-between in case of clinical deterioration according to caregivers’ evaluation. All participants will be also followed-up on day 28 for an interview to follow-up on Serious Adverse Events (SAEs), as well as to collect information on secondary consultations and hospitalisation, or death. A follow-up extra visit at day 91 (month 3) can be conducted for an interview to ask for hospitalisation or death.

## Methods: participants, interventions and outcomes

### Study setting

The trial will be conducted in the outpatient departments of selected health facilities in two rural and semi-urban settings of sub-Saharan Africa with a high burden of febrile illness.

<u>Mopeia district, Zambézia province, Mozambique.</u> Mopeia is a rural district of approximately 136,500 inhabitants with a very high malaria burden, an HIV prevalence of 12.6% among adults aged 15–49 years and an estimated tuberculosis incidence of 900 per 100,000 [43]. Malaria prevalence in children under 5 reaches 62–75% at the peak of the rainy season (November to April) [43]. The trial can recruit at Centro de Saúde de Mopeia Sede, which serves as the district hospital (16 inpatient beds, oxygen therapy, parenteral antibiotics and a clinical laboratory), and at Centro de Saúde de Chimuara, a peripheral health post with limited inpatient capacity located 80 km away. These facilities received on average 995 and 368 outpatient visits per month from children under 5 in 2022, respectively. Patients requiring a higher level of care are referred to Quelimane Hospital.

<u>Lambaréné, Moyen-Ogooué province, Gabon.</u> Lambaréné is a semi-urban town of approximately 39,000 inhabitants, located 254 km from Libreville. Malaria transmission peaks during the rainy season (October to June), and adult HIV prevalence is 5.8%. The Albert Schweitzer Hospital (30 inpatient beds, oxygen therapy, parenteral antibiotics, pharmacy and clinical and microbiology laboratories), will be the main study site for this clinical trial. The Georges Rawiri Hospital (the public hospital of Lambaréné) also has inpatient capacities. Aside from the outpatient visits, patients requiring higher level of care are or admission are referred to Albert Schweitzer Hospital and The Georges Rawiri Hospital.

The Centre de Recherches Médicales de Lambaréné (CERMEL) provides laboratory and field support, and it is the responsible for participants’ recruitment for various clinical trials.

At both study sites, clinicians follow national guidelines for the management of febrile illness in children based on WHO IMCI. To understand severity outcomes of patients attending routine care, an observational study will be conducted previously to the clinical trial in both sites. Febrile participants will be included and followed up over 28 days to collect clinical outcomes.

### Characteristics of the people who are needed for the trial

| **Characteristic** | **The people we would expect to see included** |
|---|---|
| Age | Children aged ≥2 months and <60 months. |
| Sex | Male/Female |
| Gender | Man/Woman |
| Race, ethnicity and ancestry | Race, ethnicity and ancestry are not eligibility criteria and will not be recorded. Because participants are recruited consecutively from the local populations served by the study facilities in rural Mozambique and semi-urban Gabon, we expect almost all participants to be Black African children from the ethnolinguistic groups of these areas. No group will be excluded on the basis of race, ethnicity or ancestry. |
| Socioeconomic status | Socioeconomic status is not an eligibility criterion. We expect most participants to come from low-income rural and semi-urban households. Data on caregiver education level and household characteristics (e.g. assets, housing materials, water and sanitation) will be collected at enrolment to calculate a socioeconomic index. |
| Geographic location | Recruiting sites:<br>1. Mopeia District (Zambezia province, Mozambique)<br>2. Lambaréné District (Moyen-Ogooué province, Gabón)<br>Sponsor location (not recruiting): Barcelona, Spain. |
| Other characteristics relevant to the trial | Not applicable. |

### Eligibility criteria

#### Inclusion criteria

Children must meet all of the following:

- Age ≥2 months and <60 months.
- History of fever for ≤7 days, or hypothermia (axillary temperature <35.5 °C), or suspected severe infection (for example, in children with moderate or severe acute malnutrition).
- Residence within the catchment area of the study facility, with the intention to remain there for the duration of the study.
- Written informed consent from a parent or caregiver.

For the RTI sub-study only, children must additionally have respiratory symptoms compatible with RTI.

#### Exclusion criteria

- Weight <2.5 kg.
- Main reason for consultation is injury, trauma or acute poisoning.
- Current enrolment in another clinical trial testing a new drug, or in a vaccine trial in the previous 3 months.
- Any other condition that, in the investigator’s judgement, makes it unlikely that the child would complete the study.

### Who will take informed consent?

Eligible children will be identified at the triage area of the outpatient department. A trained consent counsellor will explain the study purpose, procedures, risks and benefits to the parent or caregiver in the local language and answer their questions. The investigators or delegated study staff will obtain written informed consent before any study procedure. Consent forms will be available in English, Portuguese (Mozambique) and French (Gabon), and in other local languages as required. For caregivers who cannot read, an impartial witness will attend the process and sign the form, and the caregiver will indicate consent with a thumbprint. Caregivers will be informed that participation is voluntary, that they may withdraw at any time and that refusal will not affect the care their child receives. One signed copy will be given to the caregiver and one kept at the site.

### Additional consent provisions for collection and use of participant data and biological specimens

The consent form will include specific consent for the storage of blood samples (plasma and cell pellets) and their future use in research on the management of febrile illness, without further consent. Caregivers of children eligible for the RTI sub-study will consent separately to the collection of digital lung auscultations, mid-turbinate nasal swabs and saliva samples. Caregivers will be informed that some samples will be shipped to ISGlobal (Spain) and Radboud University Medical Center (the Netherlands) for analysis.

Cell pellets from day 1 blood samples will be stored at ISGlobal (collection C.0000573, Biobanco HCB-IDIBAPS) to preserve DNA and RNA for future research on infections. Nasal swab DNA from the RTI sub-study will be used for microbiome analysis. Residual samples will be stored at ISGlobal for 15 years and then destroyed. Future use is covered by the study consent, and samples will be shared only under material transfer agreements.

### Intervention and comparator description

#### Intervention description

The intervention arm is making the decision to discharge home vs admit/observe the patient based on the IMCI guidelines (standard of care) plus the assessment of suPAR levels with the suPARnostic® Quick Triage test. The suPAR thresholds used in the intervention arm are derived from studies in acute medical patients, in which levels <4 ng/mL support safe discharge and levels >6 ng/mL indicate high risk [18, 21]. Because children with uncomplicated malaria have higher suPAR levels than children with other infections [28, 37, 38], higher thresholds will be applied when malaria is confirmed.

A trained study staff member, in a separate room, will measure suPAR with the suPARnostic® Quick Triage test and provide the result to the routine clinician. The result classifies the child into one of three risk categories, using a traffic-light colour system (Table 1). Clinicians will be instructed to admit for observation any child with suPAR ≥4 ng/mL (≥6 ng/mL if malaria is confirmed). Children with suPAR ≥6 ng/mL (≥8 ng/mL if malaria is confirmed) will be recommended close monitoring, and the need for additional laboratory tests will be evaluated. Children below these thresholds may be discharged at the clinician’s discretion, based on IMCI. If the clinician considers that a low-risk child needs admission, the child will be admitted regardless of suPAR level.

**Table 1.** suPAR thresholds and recommended management in the intervention arm.

| Risk category | suPAR, no confirmed malaria | suPAR, confirmed malaria | Recommended management |
|---|---|---|---|
| Low (green) | <4 ng/mL | <6 ng/mL | Discharge home if no IMCI-danger signs are present |
| Moderate (yellow) | ≥4 to <6 ng/mL | ≥6 to <8 ng/mL | Admit for observation |
| High (red) | ≥6 ng/mL | ≥8 ng/mL | Admit for inpatient care and prioritise care; consider additional laboratory tests |

#### Investigational device

The suPARnostic® Quick Triage test (ViroGates A/S, Denmark) is an in vitro diagnostic test that quantifies suPAR in EDTA plasma.

The suPARnostic® Quick Triage test is composed of:

a. suPARnostic® Quick Triage Test kit containing:

- Safety lancets and alcoholic wipes for performing the finger pricks.
- suPARnostic® POC+ Transfer Pipette for transfer of the capillary blood into Solution D, EDTA coated; packaged in transparent resealable plastic pouch.
- suPARnostic® POC+ Solution D as detection antibody solution, containing biotinylated mouse-anti-human-suPAR antibodies diluted in PBST and blocking solution, each filled with 225 μl in transparent dropper bottles and packaged in transparent resealable plastic pouch.
- suPARnostic® POC+ Filter Dropper containing filter membranes for blood-plasma separation and sample application, packaged in transparent resealable plastic pouch.
- suPARnostic® POC+ Lateral flow Test Chip device made with immobilized rat-anti-human suPAR capture antibodies and proprietary immobilized control antibodies, packaged in aluminium pouch with desiccant.
- suPARnostic® POC+ Cartridge (shrink-wrapped) containing three assay reagents for the analysis in the QT Flex Reader:

- 5 ml washing solution containing PBST.
- 5 ml enzyme solution containing enzyme stabilizer and streptavidin conjugated HRP.
- 5 ml chemiluminescence solution containing HRP-substrate.
b. suPARnostic® Quick Triage FLEX reader.

From blood draw in EDTA-tub collected at recruitment, 100 µL are separated for suPARnostics® POC test, which are centrifuged to obtain plasma. 10 µL of plasma is mixed with 100 µL of the assay buffer. Then, 60 µL of the mix is applied to a lateral flow test cassette with immobilised capture antibodies. The cassette is introduced and analysed automatically by the QT Flex Reader, which uses chemiluminescent detection and reports a quantitative result between 2 and 15 ng/mL after 20 minutes Results are displayed in the screen, and can be downloaded in PDF format.

Designated and trained study staff will perform the point-of-care test following a standard operating procedure. The identity of the operator, the QR codes of the sample and test cartridge, the date and time of the test and any technical issue will be recorded in the case report form.

### Criteria for discontinuing or modifying allocated intervention/comparator

The intervention/comparator are administered only once at enrolment and involve no investigational medicinal product, so no modification of the allocated intervention is foreseen. Participants may withdraw from the study at any time, or be discontinued at the investigator’s discretion (for example, after a serious adverse event, loss to follow-up, or a protocol deviation). When possible, an early termination visit will record SAEs, danger signs, concomitant medications and health facility attendance. Withdrawn participants will not be replaced.

### Strategies to improve adherence to intervention/comparator

Clinicians’ adherence to the suPAR-based recommendations will be monitored through the second clinical assessment, during which study clinicians will correct non-adherent discharge decisions. Regular reminders on the use and interpretation of suPAR results will be given to reduce the risk that clinicians investigate low-risk children less thoroughly. Participants may differ from the clinical recommendations and request a voluntary discharge. In this case, designated study staff will try to explain risks of this decision; however, voluntary discharges can happen as it may happen during usual routine care. These participants will be followed up for safety reasons.

### Relevant concomitant care permitted or prohibited during the trial

All routine care is permitted. Participants will receive treatment for their clinical diagnosis according to national guidelines in both arms. HIV voluntary counselling and testing will be offered to all participants according to age-based national guidelines. Children newly diagnosed with HIV will be referred to HIV care services, and their mothers offered testing if their status is unknown.

### Provisions for post-trial care

At the end of follow-up, participants will continue to receive routine care at their health facility. The sponsor holds trial insurance covering negligent and non-negligent harm associated with the protocol. Participants who experience an SAE will be referred to the designated hospital for management, with transport provided or reimbursed. The trial budget cannot fund national introduction of the point-of-care test; the investigators will inform policymakers and funders of the findings early to support decisions on uptake.

### Outcomes

#### Primary outcome

The primary outcome is the proportion of inappropriate discharges among discharged children at the first clinical assessment, compared between arms. Inappropriate discharge is a composite of one or more of the following in a child discharged at the first assessment:

1. Presence of a WHO danger sign at baseline.
2. Presence of a WHO danger sign on day 3 post-discharge.
3. An additional visit to a health facility, or admission, by day 7 post-discharge.
4. Death by day 7 post-discharge.

The absence of all of these is considered an appropriate discharge. The outcome captures both under-triage at the first visit (components 1 and 2) and its consequences in the following week (components 3 and 4). It is evaluated at the first assessment because this reflects routine clinical practice. The denominator is the number of children discharged home at the first clinical assessment in each arm, so the outcome is the proportion of discharges that were inappropriate.

#### Secondary outcomes

1. Proportion of secondary consultations or admissions on days 7 and 28.
2. Proportion of deaths on days 7 and 28.
3. Proportion of referrals of mild infections to higher-level facilities on days 7 and 28.
4. Proportion of children diagnosed with severe disease as defined by IMCI (very severe disease, severe pneumonia, severe dehydration, severe persistent diarrhoea, very severe febrile disease, severe complicated measles, complicated severe acute malnutrition, mastoiditis and severe anaemia) on days 3 and 7.
5. Median time to symptom resolution up to day 28.
6. Median length of hospital stay up to day 28.
7. Proportion of children with SAEs on days 3, 7 and 28.
8. Proportion of inappropriate discharges by major aetiological diagnosis (malaria, respiratory and gastrointestinal infections) and in malnourished and HIV-positive children.
9. Appropriateness of discharge decisions based on IMCI enhanced by suPAR levels quantified with suPARnostic® and other markers, compared with the clinical scores ED-PEWS, LqSOFA and LODS.
10. Secondary consultations, admissions, mortality and median length of stay in both arms compared with routine healthcare data.
11. Levels of suPAR, sTREM-1 and other circulating markers of endothelial function, angiogenesis, inflammation and intestinal barrier function at baseline and day 3, and their association with clinical outcomes.

#### Exploratory outcomes

1. Proportion of secondary consultations, admissions and deaths at day 91.
2. Accuracy of B-Triage to predict 28-day mortality and other severity outcomes.
3. In the RTI sub-study: levels of mucosal immune and endothelial markers in saliva at baseline and day 3; bacterial and viral species in nasal swabs and their association with mucosal markers, susceptibility and prognosis; and the performance of DeepBreath to diagnose pneumonia.

### Adverse event reporting and harms

The intervention is a diagnostic test that involves a finger prick and no investigational medicinal product, so adverse reactions are not expected, and only SAEs will be recorded up to day 28. The main foreseeable risks are minor discomfort or bruising from blood sampling, and the possibility that clinicians examine children with low suPAR levels less thoroughly. The latter will be mitigated by the second clinical assessment and by regular reminders. The intervention may also increase admissions, so the participating facilities have been checked for sufficient observation and inpatient capacity.

SAEs are defined according to ICH-GCP as any untoward medical occurrence that results in death, is life-threatening, requires or prolongs hospitalisation, results in persistent disability, is a congenital anomaly or is otherwise medically important. Admissions planned before enrolment, or for routine management of the febrile episode without clinical deterioration, will not be considered SAEs. Severity will be graded with the Common Terminology Criteria for Adverse Events (grades 1–5), and investigators will assess the relationship of each SAE with the study procedures. Standardized language using MedDRA codes will be used, so that SAEs are grouped appropriately for analysis and reporting. At each visit, caregivers will be asked open, non-leading questions about changes in the child’s condition. SAEs will be recorded on a specific report form, reported to the sponsor and ethics committees according to local requirements and the DSMB charter, and followed until resolution, stabilisation or loss to follow-up.

### Participant timeline

All participants will be assessed on day 1 (screening, enrolment, randomisation and both clinical assessments) and followed up on day 3 and day 7 (±1), at home or at the health facility depending on whether they were discharged or admitted. Caregivers will be asked to return at any time if the child deteriorates. On day 28 (±3), a mandatory follow-up interview by telephone, or a home visit if telephone contact fails or a SAE remains open, will collect information on health facility visits, admissions, symptoms, SAEs and death. An optional interview on day 91 (±5) will record admissions and deaths. The participant timeline, including schedule of enrolment, interventions and assessments is shown in Figure 2.

**Figure 2.**
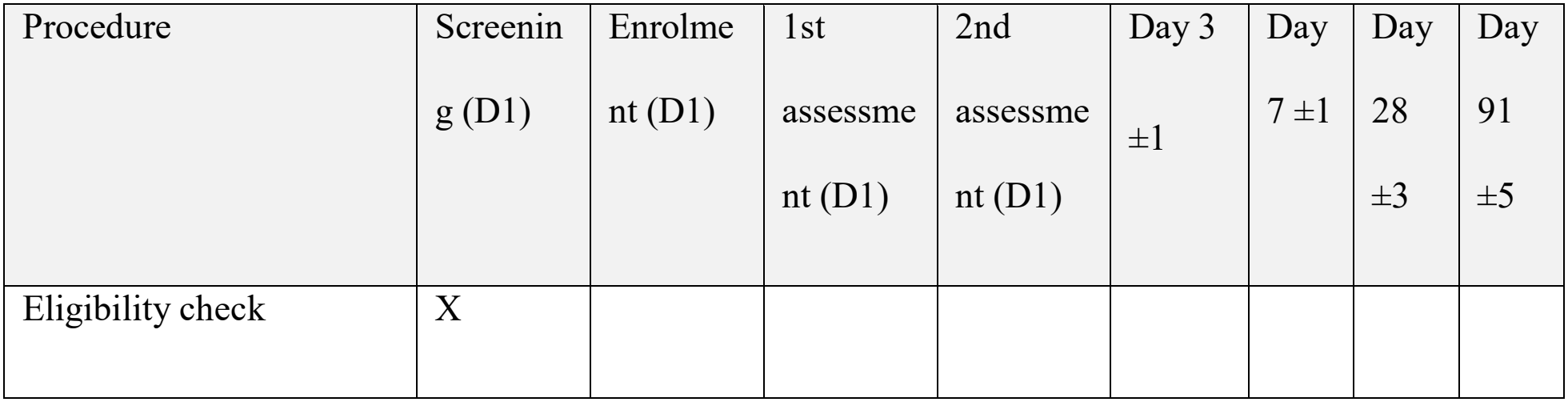
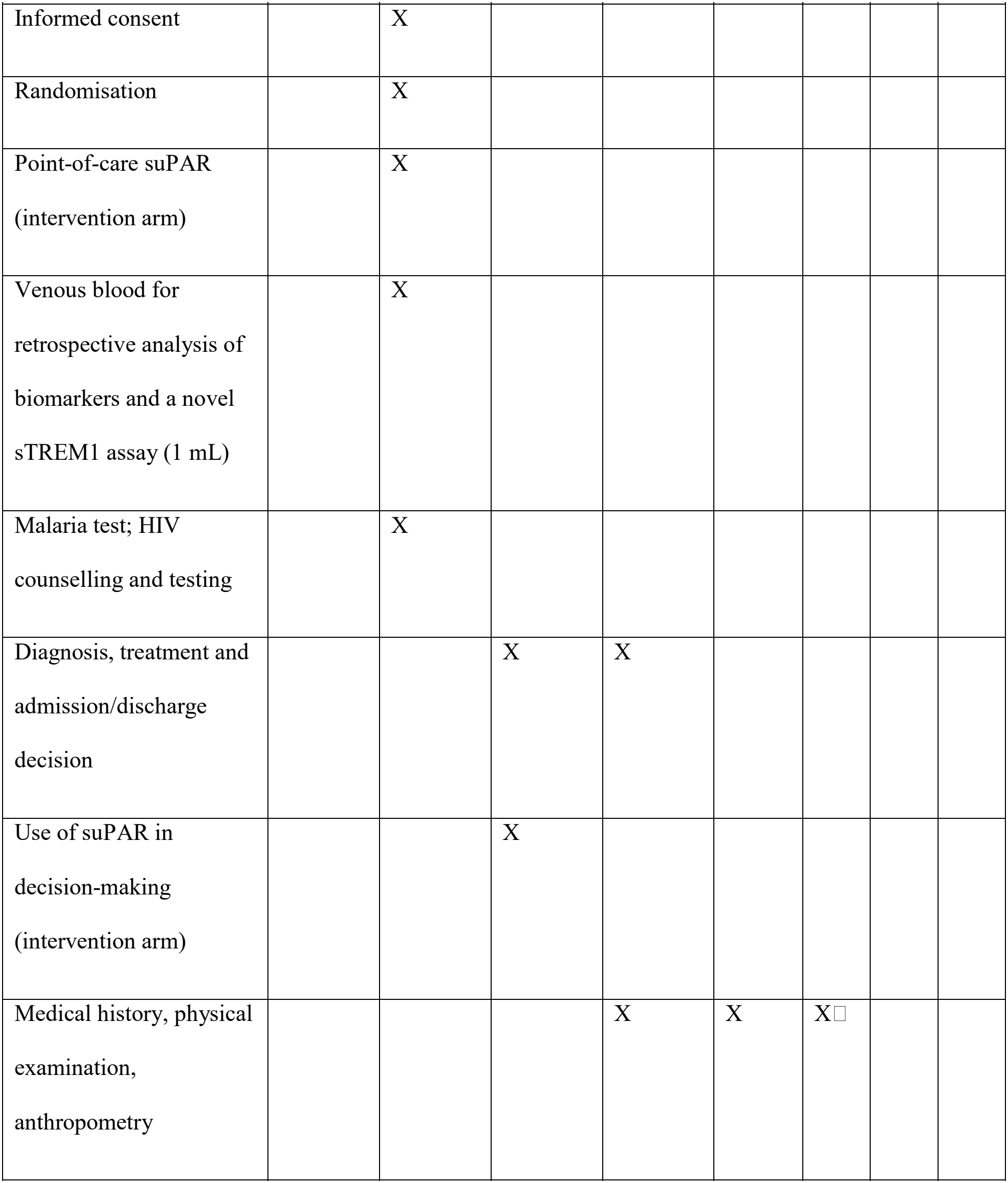
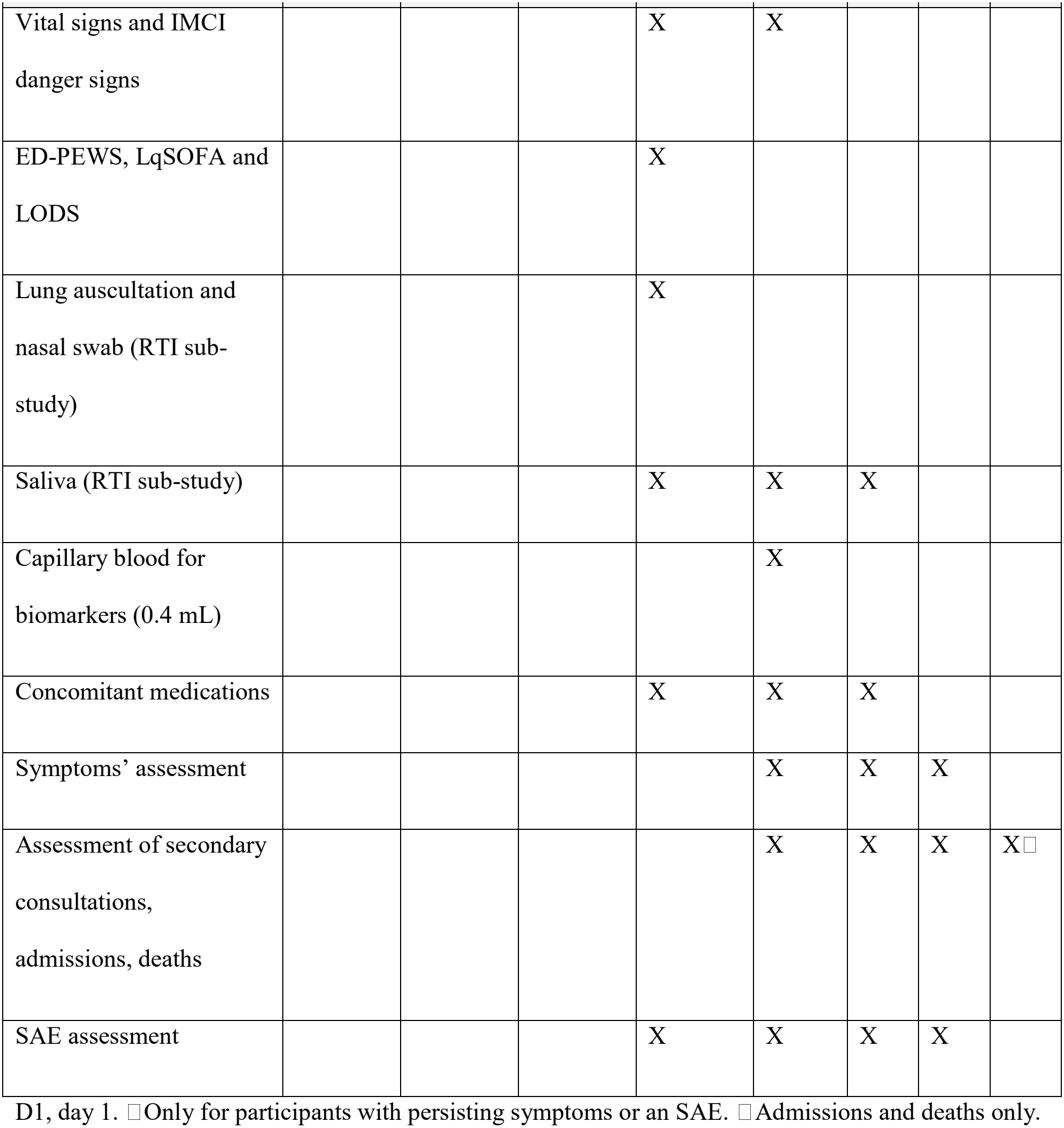
Schedule of enrolment, interventions and assessments

### Sample size

The sample size is based on the primary outcome and a superiority design. The expected proportion of inappropriate discharges in the control arm was estimated from existing data on each component of the composite. In the FIEBRE study, 1.5–2% of febrile outpatients discharged home in Mozambique and Malawi had two or more danger signs. Records from the Manhiça District Hospital (Mozambique) from 2004 to 2020 showed that 5% of febrile outpatients under 5 had a secondary consultation by day 7. Mortality by day 7 after outpatient discharge was estimated at 0.3%. Because the components are not mutually exclusive, the most frequent one (5%) was used as a conservative estimate of the control-arm proportion.

A relative reduction of 40% (from 5% to 3%, or 20 fewer inappropriate discharges per 1000 children) was considered clinically relevant. With 1:1 allocation, 80% power and a significance level (α) of 0.05, 1184 children per arm are needed. Allowing for 10% loss to follow-up by day 7, 1303 children per arm (2606 in total) will be enrolled. Under an alternative assumption of a 7% control-arm proportion, which may apply to the more rural Mopeia site, 711 children per arm would be needed (782 allowing for loss to follow-up). To ensure that each country is adequately powered, the same sample size of 2606 children will be enrolled in each country, for a total of 5212. Allocation is by 7-day period within each facility to facilitate adherence to a single decision-making strategy. Because admission and discharge decisions are driven by each child’s clinical presentation according to IMCI (with or without suPAR), clinicians work across both arms, and the short-randomised periods balance seasonal variation in disease between arms, correlation of outcomes within periods is expected to be negligible, and no inflation for clustering was applied. Variation between clinicians will be accounted for as a random effect in the analysis.

### Recruitment

All consecutive febrile children attending the outpatient departments of the selected facilities will be screened at triage. Recruitment is planned over 24 months. Community meetings will be held before the trial starts to present the study to communities and health facility staff, and to encourage participation. The sites were selected for their high patient volume and their experience in conducting clinical trials. An interim sample size re-estimation is planned when 30% of participants have been recruited at each site (see Interim analyses {28b}).

### Assignment of interventions: randomisation

#### Sequence generation: who will generate the sequence

The Data Management & Statistics Department at the Centre de Recherches Médicales de Lambaréné (CERMEL) is in charge of preparing a computer-generated sequence of 7-day blocks for each facility.

#### Sequence generation: type of randomisation

Randomisation will be by time period within each health facility. The unit of randomisation is a block of 7 consecutive days, and all eligible children enrolled at a facility during a block will be managed with the strategy allocated to that block. Allocating by week rather than by child allows facility staff to apply a single decision-making approach (IMCI alone, or IMCI enhanced by suPAR) throughout each period, which makes adherence easier and limits contamination between strategies. A 7-day period is short enough to keep seasonal variation in illness balanced between arms. Randomising periods within facilities, rather than allocating whole facilities, accounts for differences between facilities in standard of care, disease incidence and the populations they serve.

#### Allocation concealment mechanism

Each participating facility will receive a randomisation list. The list will be in hands of each site clinical coordinator, and will not be accessible to recruiting staff. The allocation of each 7-day block will be revealed only at the start of that block. Because staff will know the current allocation while recruiting, all consecutive eligible febrile children will be screened and offered enrolment, and screening logs will be monitored to detect any difference in enrolment between intervention and control periods.

#### Implementation

Study recruiters will screen and enrol all consecutive eligible children. The arm allocated to the current block will be recorded for each participant in the randomisation module of the eCRF. During intervention blocks, study staff trained in the point-of-care test will measure suPAR for every enrolled child; during control blocks, no suPAR result is generated or disclosed.

### Assignment of interventions: blinding

#### Who will be blinded

This is an open-label trial. Blinding of clinicians and caregivers is not possible because the intervention consists of providing the suPAR result to the clinician. Neither the study staff assessing outcomes during follow up or the study statistician are blinded to allocation.

#### How will be blinding be achieved

Not applicable, as the trial is open-label.

#### Procedure for unblinding if needed

Not applicable, as the trial is open-label.

### Data collection and management

#### Plans for assessment and collection of outcomes

Outcome data (clinical, laboratory and vital status) will be collected by study clinicians and field staff during scheduled and unscheduled visits, using standardised questionnaires for each visit. Clinical examinations will follow IMCI, and danger signs will be assessed using a systematised WHO IMCI checklist. ED-PEWS, LqSOFA and LODS will be recorded at the second assessment. Height-for-age or length-for-age z-scores will be calculated from anthropometric measurements. All study staff will be trained on the protocol and procedures, and hold Good Clinical Practice certification.

##### Biological samples

On day 1, 1 mL of venous blood (or 0.6–1 mL by finger prick if venepuncture is not possible) will be collected in EDTA tubes for biomarker analysis, plus a finger-prick sample for a malaria rapid diagnostic test or blood slide. In the intervention arm, 100 µL of venous blood (or capillary if venous was not possible) will be used for the suPAR test. On day 3, 0.4 mL of capillary blood will be collected. In the RTI sub-study, a mid-turbinate nasal swab will be collected on day 1 and saliva on days 1, 3 and 7. Total blood volumes will not exceed 2.5% of total blood volume in 24 hours or 7.5% over 8 weeks, which is more conservative than WHO-referenced limits [44].

Plasma collected at day 1 and 3 will be separated, aliquoted and stored at −20 °C at the sites (CISM field laboratory in Mopeia and CERMEL laboratory in Lambaréné) before transfer to −80 °C storage. At the end of the trial, circulating markers of endothelial function, angiogenesis, inflammation and intestinal barrier function will be measured at ISGlobal (Barcelona, Spain) by ELISA and high-throughput platforms such as Luminex or Olink. For control-arm participants, 50 µL of plasma will be used for retrospective assessment of a novel assay measuring sTREM1 biomarker. Mucosal immune markers in saliva (secretory IgA, IgG and immune mediators) will be analysed at Radboud University Medical Center (Nijmegen, the Netherlands), and nasal swabs will undergo bacterial PCR and 16S rRNA sequencing at ISGlobal. Results of these analyses will not be returned to participants or used for clinical management.

#### Plans to promote participant retention and complete follow-up

Locator information, including address and several telephone numbers, will be collected at enrolment. Caregivers who miss a scheduled visit will receive reminders and active follow-up, including home visits by field workers. Travel to study visits will be reimbursed according to local practice. The day 28 and day 91 interviews will be done by telephone, or by a home visit when telephone contact fails. For participants who withdraw, secondary admissions and mortality will be ascertained at days 28 and 91 when possible.

#### Data management

Data will be collected directly on tablets using an eCRF in Research Electronic Data Capture (REDCap), with standardised questionnaires for each visit. Data entered in the eCRF will be considered source documents. The eCRF includes range and consistency checks that trigger alerts when implausible values are entered. Data will be transmitted to secure databases hosted at each site. Data from the point-of-care device will be anonymised at the time of measurement and transferred to REDCap using only the study number. Laboratory results will be stored in separate databases and merged with clinical data for analysis. Data management will follow identical SOPs at both sites, coordinated by the data management and statistics work package (University of Tübingen). Investigators responsible for quality assurance at each site will review eCRFs prospectively for completeness, validity and protocol adherence.

#### Confidentiality

Each participant will be assigned a unique study identification number, and no names will be used in study databases, samples or reports. Paper documents, including signed consent forms, will be stored in locked cabinets, and electronic data on password-protected systems accessible only to authorised staff. Monitors, auditors, ethics committees and regulatory authorities may access source documents for verification. Original consent forms and study documents will be kept for 25 years after the end of the study.

### Statistical methods

#### Statistical methods for primary and secondary outcomes

All analyses are described in detail in the EChiLiBRiST statistical analysis plan (SAP; deliverable D5.5, version 2), which will be updated if required before database lock. The final analysis will be performed once all participants have completed the day 91 follow-up. Baseline characteristics (demographics, site, anthropometry, vital signs and clinical status) will be summarised by arm, using means and standard deviations or medians and interquartile ranges for continuous variables, and counts and percentages for categorical variables.

For the primary outcome, the risk ratio (RR) of inappropriate discharge by day 7 (intervention vs control) will be estimated with a generalised linear mixed-effects model including the clinician performing the first assessment as a random intercept. The model will use a binomial error distribution and log-link function. Model-based standard errors and corresponding 95% confidence intervals (CIs) will be used, unless there are concerns regarding misspecification of the variance structure or dependence between observations; where a modified Poisson regression approach is used as an alternative to the binomial model, robust (sandwich) standard errors will be applied. Unadjusted and adjusted RRs will be presented; the adjusted model will consider health centre, study site or country, demographic characteristics, geographical information, clinical and health status indicators and vital signs, retaining clinically relevant and statistically significant variables. Superiority will be concluded if the upper bound of the two-sided 95% CI of the RR is below 1, equivalent to a one-sided test at α=0.025.

Secondary outcomes will be analysed as follows:

- Binary outcomes (severe disease on days 3 and 7; secondary consultations, admissions and mortality on days 7, 28 and 91): as for the primary outcome.
- Time-to-event outcomes (length of hospital stay and time to symptom resolution up to day 28): Cox regression, with unadjusted and adjusted hazard ratios; the proportional hazards assumption will be checked with Schoenfeld residuals.
- Count outcomes (number of clinical events): Poisson regression with a log link, reporting incidence rate ratios.
- Continuous outcomes (such as anthropometry): linear models, reporting mean differences.
- Biomarker levels: generalised linear models, with discrimination for clinical outcomes assessed by the AUROC; longitudinal changes between baseline and day 3 will be analysed with linear mixed-effects models including arm and site.
- Safety: grade 3–4 events and SAEs will be coded with MedDRA and compared between arms as incidence rates.

Analyses will be performed in R (version 4.2 or later).

#### Who will be included in each analysis

The primary analysis will be by intention to treat (ITT), including all randomised participants; for the primary outcome, the analysis population is all randomised children discharged at the first clinical assessment. A per-protocol population will include participants who completed follow-up to day 28 without major protocol deviations; it will be used for sensitivity analyses of the primary outcome and, if the primary outcome differs by more than 1 percentage point between populations or there is evidence of bias, of secondary outcomes. The safety population will include all participants who underwent the allocated assessment.

#### How missing data will be handled in the analysis

Few missing data are expected. The primary analysis will include participants with available primary outcome data. Sensitivity analyses will assess the impact of missing primary outcome data by assuming that all participants lost to follow-up either did or did not experience the outcome, and multiple imputation may also be used.

#### Methods for additional analyses (e.g., subgroup analysis)

Prespecified subgroup analyses of the primary outcome and its components will be performed by study site, nutritional status (weight-for-age z-score categories), HIV status, socio-economic status (terciles), season (terciles of rainfall in the previous 6 months) and main aetiological diagnosis (malaria, respiratory and gastrointestinal infection). Treatment effects within subgroups will be estimated and effect modification tested with interaction terms. The prognostic accuracy of suPAR will be compared with that of ED-PEWS, LqSOFA and LODS, as well as with other biomarkers analysed retrospectively.

#### Interim analyses

Two interim analyses are planned. A sample size re-estimation will be performed at each site when about 30% of participants have been recruited (around 800 children per site), comparing the observed pooled event and drop-out rates with those assumed. An interim analysis of the primary outcome will be performed when about 60% of participants have contributed primary outcome data (around 1600 children per site), or at a time suggested by the Data and Safety Monitoring Board (DSMB). Critical values and futility bounds will be defined on the relative risk scale. Efficacy boundaries will follow an O’Brien–Fleming-type alpha-spending function and non-binding futility boundaries an O’Brien–Fleming-type beta-spending function, maintaining an overall one-sided significance level of 2.5% and 80% power [45, 46]. The trial will be stopped for safety if the proportion of inappropriate discharges by day 7 is 2 percentage points or higher in the intervention arm than in the control arm. Interim analyses will be performed by an independent statistician together with the DSMB statistician, and the DSMB will make recommendations to the investigators. The sponsor makes the final decision to terminate the trial.

#### Protocol and statistical analysis plan

The full protocol is available from the corresponding author on request. The statistical analysis plan version 2 is available at the public repository of the European Union, (accessible at https://cordis.europa.eu/project/id/101057114/results/es), at it will be updated if required before database lock. De-identified participant-level data will be made available for meta-analyses once the trial analysis is complete, and a full de-identified dataset will be shared no later than 5 years after publication. Requests will be reviewed by a Data and Sample Access Committee to ensure use is consistent with consent and ethics approvals.

### Oversight and monitoring

#### Composition of the coordinating centre and trial steering committee

The trial is part of the EChiLiBRiST project, coordinated by ISGlobal (Barcelona, Spain). A trial coordinating group at ISGlobal, comprising the chief investigator, scientific coordinator, clinical trial coordinator, safety coordinator and project manager, is responsible for day-to-day management. Its tasks include preparing the protocol and amendments, organising Project Steering Committee and DSMB meetings, central monitoring, data verification, randomisation, shipment of point-of-care tests to sites, reporting SAEs to ethics committees and regulators, and preparing reports for the DSMB, ethics committees and the funder. The group liaises closely with site principal investigators and their teams, and with the project’s data manager and statisticians. The sponsor coordinating group meets weekly with the staff in charge of the trial implementation at site level.

The Project Steering Committee is the main governance body. It is chaired by the EChiLiBRiST chief investigator and co-chaired by an external expert in prognostic biomarkers, and includes all work package leaders and site principal investigators. It approves the protocol, statistical analysis plan, dissemination and publication plans and data management plan, monitors progress and ensures the quality and standardisation of research methods. The Project Steering Committee holds meetings every two months.

#### Composition of the data monitoring committee, its role and reporting structure

An independent DSMB has been established for the EChiLiBRiST project. It has five members with expertise in clinical trials, paediatrics and child health, biomarkers and statistics, independent of the sponsor and investigators. The DSMB will monitor the safety and efficacy of the intervention, the validity and integrity of the data and the pace of recruitment. It will meet at least twice a year during data collection, review unblinded data and the interim analyses, and recommend to the investigators whether to continue, modify or stop the trial. Its responsibilities, procedures, and declaration for any conflict of interest, are described in a DSMB charter, available at https://ec.europa.eu/research/participants/documents/downloadPublic?documentIds=080166e50ef4aee6&appId=PPGMS.

#### Frequency and plans for auditing trial conduct

An external clinical research organisation contracted by the sponsor will conduct monitoring visits at trial initiation, regularly during the trial and at close-out, supplemented by remote monitoring when needed.

An internal quality control team at each site will conduct regular internal monitoring. The sponsor’s quality unit at ISGlobal, which is independent of the research groups, will audit the monitoring process, accompanying the monitor on at least one site visit. Audits and inspections by the sponsor, ethics committees or regulators may take place at any time. Laboratory performance will be audited regularly according to SOPs.

#### Plans for communicating important protocol amendments to relevant parties (e.g. trial participants, ethical committees)

ISGlobal, as coordinating centre, will prepare and communicate any important protocol amendments (for example, changes to eligibility criteria, outcomes or analyses) to investigators, ethics committees, regulatory authorities, the trial registry, journals and, where relevant, participants. No amendment will be implemented before approval, except when necessary to eliminate an immediate hazard to participants.

#### Dissemination policy

Results will be submitted to peer-reviewed international journals in paediatrics, infectious diseases, global health and diagnostics, and presented at international scientific meetings, with adequate leadership and representation of local researchers. Summary results will be disclosed within 12 months of primary study completion, as required by the funder. Findings will be shared with the ethics committees, ministries of health, WHO and other policymakers, and with participating communities through community advisory boards and health committees. Project updates are published on the EChiLiBRiST website (https://echilibrist.org/).

## Discussion

Triage of febrile children in sub-Saharan Africa still relies almost entirely on clinical signs, which are difficult to recognise and interpret consistently. EChiLiBRiST Trial 1 will provide, to our knowledge, the first evidence on whether giving clinicians a point-of-care suPAR result improves admission and discharge decisions for febrile children in low-resource outpatient settings, a use case prioritised by international stakeholders [12]. Unlike diagnostic biomarkers used to guide antibiotic prescription, as in the e-POCT trial [47], suPAR is used here as a pathogen-agnostic prognostic marker of the host response.

The primary outcome is based on the first clinical assessment, performed by routine facility staff, so the results reflect how the test would complement real clinical practice. A second, systematised assessment by a study clinician then ensures that no child with a danger sign is sent home, which is essential for participant safety while providing the information needed to assess missed danger signs at baseline. Randomising 7-day periods facilitates adherence to one decision-making approach at a time and limits contamination, and malaria-specific thresholds address the higher suPAR levels observed in uncomplicated malaria [28, 37, 38]. The main limitations are the open-label design, the risk of selective enrolment, and suPAR thresholds derived mainly from adults, which the trial will help to refine. The intervention may also increase admissions, with consequences for workload and costs that will need to be weighed against any reduction in inappropriate discharges.

If the trial shows a benefit, it will support the integration of suPAR biomarker assessment into paediatric triage algorithms and inform WHO and national policymakers. The biomarker data collected will also support the development of next-generation, affordable triage tests for enhanced risk-stratification strategies of febrile children.

## Data Availability

No data yet available, it is a the RCT protocol

## Trial status

Recruitment started on 2 July 2025, and is expected to be completed by August 2027.

## Abbreviations

AUROC: Area under the receiver operating characteristic curve
CERMEL: Centre de Recherches Médicales de Lambaréné
CI: Confidence interval
CISM: Centro de Investigação em Saúde de Manhiça
DSMB: Data and Safety Monitoring Board
eCRF: Electronic case report form
ED-PEWS: Emergency Department Paediatric Early Warning Score
GCP: Good Clinical Practice
IMCI: Integrated Management of Childhood Illness
ITT: Intention to treat
LMICs: Low- and middle-income countries
LODS: Lambaréné Organ Dysfunction Score
LqSOFA: Liverpool quick Sequential Organ Failure Assessment
RR: Risk ratio
RTI: Respiratory tract infection
SAE: Serious adverse event
SAP: Statistical analysis plan
SOP: Standard operating procedure
sTREM-1: Soluble triggering receptor expressed on myeloid cells-1
suPAR: Soluble urokinase plasminogen activator receptor
WHO: World Health Organization

## Acknowledgements

We acknowledge participating children and caregivers, health facility staff in Mopeia and Lambaréné, the community leaders, and the DSMB members.

## Authors’ contributions

BB is the lead coordinating investigator. BB, QB, and PM conceived the trial and led protocol development. QB is the EChiLiBRiST principal investigator and BB its scientific coordinator. IM and RM are the site principal investigators in Mozambique and Gabon, respectively. PM is the clinical coordinator at ISGlobal, and SMM and RM are the site clinical coordinators. AA contributed to study design and preparation. LM is work package 3 leader. MR led the statistical design. MM is leading the social sciences component. PM and BB drafted the manuscript. All authors read and approved the final manuscript.

## Availability of data and materials

The final trial dataset will be held jointly by the sponsor (ISGlobal) and the implementing institutions (CISM and CERMEL), and made available to EChiLiBRiST partners for analysis under a data sharing agreement. De-identified data will be available to other researchers on reasonable request, subject to approval by the Data and Sample Access Committee, as described in {31c}.

## Ethics approval and consent to participate

The trial will be conducted in accordance with the Declaration of Helsinki, ICH-GCP guidelines and national regulations. The protocol has been approved by the Hospital Clínic de Barcelona Ethics Committee (Spain) [reference: HCB/2024/0322, date: 13/11/2024 (V1.4), 07/05/2025 (V2.1), 06/10/2026 (v2.2); the Comité Institucional de Bioética do CISM and the Comité Nacional de Bioética para Saúde (Mozambique) [107/CNBS/24; first approval 17 March 2025; current version (v2.2) approved; RTI sub-study 721/CNBS/25, approved 18 November 2025], with regulatory authorisation from the Autoridade Nacional Reguladora de Medicamentos (ANARME) [3536/380/ANARME de 22 de Maio de 2025]; and the Comité d’Ethique Institutionnel of CERMEL (Gabon) [CEI-013/2024; first approval 24 April 2025; current version (v2.2) approved 24 February 2026], with authorisation from the national medicines agency, ANMAPS [009195/ANMAPS/DG]. Written informed consent will be obtained from a parent or caregiver of every participant before any study procedure.

## Consent for publication

Not applicable. No identifying information about individual participants will be published. A model consent form is available from the corresponding author on request.

